# Prevalence, patterns, and associated factors of medically certified sickness absence among staff of a tertiary hospital in Enugu, Nigeria: a cross-sectional study

**DOI:** 10.64898/2026.12.29.26371698

**Authors:** Cynthia Nwamaka Ekochin, Ebuka Louis Anyamene, Chibuike Joshua Anyadiegwu, Obinna Johnkennedy Anyadimaju, Emmanuel Kosisochukwu Anyadioha, Christiandolus Osaeloka Ekwueme

## Abstract

**Introduction:** Medically certified sickness absence reduces workforce availability, disrupts healthcare delivery, and may compromise patient care, yet evidence on its burden and determinants among tertiary hospital staff in Southeast Nigeria remains limited. This study determined the prevalence, patterns, and determinants of medically certified sickness absence among hospital staff of the University of Nigeria Teaching Hospital (UNTH), Enugu.

**Methods:** We conducted a descriptive cross-sectional study among 422 hospital staff selected through multistage stratified sampling with proportionate allocation across five occupational strata. Data were collected using a structured, interviewer-administered questionnaire and analysed in IBM SPSS version 27 with multivariable logistic regression. Univariable and multivariable binary logistic regression analyses were performed, and adjusted odds ratios (AORs) with 95% confidence intervals (CIs) were reported.

**Results:** The 12-month prevalence of medically certified sickness absence was 15.9%, with most reported absences lasting 2–3 days. Malaria and other infectious illnesses were the leading reported causes (67.2%), followed by musculoskeletal (37.3%) and gastrointestinal conditions (23.9%). Nearly half of respondents (49.5%) reported working while ill. In the adjusted analysis, work-related injury or occupational exposure (AOR 6.17, 95% CI 2.88–13.20), employment duration greater than 5 years (AOR 3.78, 95% CI 1.78–8.02) and non-clinical staff category (AOR 3.32, 95% CI 1.62–6.81) were independently associated with higher odds of medically certified sickness absence.

**Conclusions:** Medically certified sickness absence affected approximately one in six hospital staff, while nearly half reported working while ill. Strengthening occupational safety, infection prevention, occupational health services and supportive sick-leave procedures may help protect staff health and workforce availability.

**Key messages:** *What is already known on this topic:*

=> Nigerian studies on health worker absence have mostly examined general absenteeism, largely in primary care, and have rarely distinguished medically certified sickness absence or considered presenteeism alongside it.

*What this study adds:*

=> Certified absence records capture only part of the burden of ill health among hospital staff: nearly half reported working while ill because they could not take sick leave.
=> Work-related injury, longer employment and non-clinical roles were associated with higher odds of certified sickness absence.

*How this study might affect research, practice or policy:*

=> Hospitals should monitor presenteeism alongside certified absence and adopt supportive sick-leave procedures that let genuinely ill staff take leave without fear of discipline or salary loss.
=> Workplace injury prevention and clearer certification procedures are priorities, and multi-centre longitudinal studies are needed.

## Introduction

Healthcare systems depend on a healthy, available workforce to deliver continuous, safe, and high-quality care. However, sickness absence is a major workforce challenge that can disrupt healthcare delivery, increase workload among available staff, contribute to burnout and compromise patient safety ^1,2^. Medically certified sickness absence refers to work absence due to illness documented by a qualified healthcare professional ^3^. Although it is a legitimate means of protecting employee health, its frequency and duration may reflect underlying occupational and organisational challenges. In healthcare settings, staff absence can further strain already limited human resources and affect continuity of care. Globally, approximately 7% of healthcare workers experience at least one episode of sickness absence in a given week ^4^.

Healthcare workers are particularly vulnerable to sickness absence because their work is often physically and emotionally demanding, involving shift duties, prolonged standing, exposure to infectious diseases and regular contact with suffering and death ^1,5^. These conditions may contribute to infectious illnesses, musculoskeletal disorders, burnout and other mental and physical health problems. The International Labour Organisation estimates that nearly three million workers die annually from work-related accidents and diseases, highlighting the wider occupational health burden ^6^. These challenges also affect patients by reducing staff availability and potentially disrupting care ^7^. Their consequences may be particularly serious in low- and middle-income countries (LMICs), such as Nigeria, where limited healthcare personnel place additional pressure on available staff. Consequently, healthcare worker absenteeism has been recognised as an important workforce and productivity challenge in Nigeria ^8,9^.

Sickness absenteeism is influenced by several demographic, occupational, psychosocial and institutional factors. These include age, job cadre, years of service, department, workload, work schedules, occupational exposures, job stress and workplace policies ^10–12^. Nurses have generally been reported to experience more sickness absence than physicians and administrative staff ^13–15^. Work schedules, particularly long shifts and night duties, have also been associated with absenteeism ^16–18^. Similarly, occupational stress and burnout may contribute to sickness absence ^19–22^. In Enugu State, burnout has been reported among up to 84.3% of resident doctors and 69% of healthcare workers ^23,24^. Organisational challenges, including delayed remuneration, weak supervision and inadequate staff welfare, have also been identified as potential contributors to absenteeism in Nigerian healthcare settings ^8,25–27^.

However, much of the existing Nigerian evidence concerns general absenteeism and does not clearly distinguish medically certified sickness absence from other forms of absence ^13,21,28^. Evidence from tertiary healthcare institutions in South-East Nigeria, including Enugu, remains limited, as previous studies have largely focused on primary healthcare and other non-tertiary settings ^9,25^. Findings from these settings may not fully reflect the occupational demands and workforce structure of tertiary hospitals.

The University of Nigeria Teaching Hospital (UNTH), Ituku-Ozalla, Enugu, is a major tertiary referral and academic healthcare institution with a diverse workforce comprising clinical and non-clinical staff. Differences in occupational responsibilities and workplace exposures may influence sickness absence across these groups. However, institution-specific evidence on the prevalence, patterns, causes and determinants of medically certified sickness absence among UNTH staff remains limited. To our knowledge, this is the first Nigerian study to examine medically certified sickness absence together with presenteeism across all hospital staff cadres; presenteeism has previously been studied mainly among doctors and nurses ^29^. Because hospital staff are central to health-system capacity and, when infectious, can transmit illness to patients, understanding both certified absence and working while ill matters for health-system resilience. This study aimed to determine the prevalence and patterns of medically certified sickness absence and identify associated occupational, psychosocial and institutional factors among staff of the University of Nigeria Teaching Hospital, Enugu. By addressing this gap, the study provides evidence to inform workforce planning, occupational health services, and sick-leave policies in tertiary hospitals, particularly in LMICs where healthcare workforce availability remains a challenge.

## Materials and Methods

### Study area, design and period

We conducted a facility-based cross-sectional study at the University of Nigeria Teaching Hospital (UNTH), Ituku-Ozalla, Enugu, in South-East Nigeria, from April to October 2026. UNTH is a tertiary referral and teaching hospital serving Enugu State and neighbouring states. Its workforce comprises clinical, allied health, administrative and support staff. The hospital’s staff clinic provides primary healthcare services to employees and issues medical certificates for sick leave. The study was reported in accordance with the STROBE guidelines for cross-sectional studies ^30^.

### Study eligibility

Eligible participants were clinical and non-clinical UNTH staff, whether permanent, contract, or temporary, who had worked at the hospital for at least six months, were present on the day of data collection, and gave written informed consent. Staff employed for fewer than six months, those on extended leave (annual, maternity/paternity, study leave, or suspension), and those declining consent were excluded.

### Sample Size Determination and Technique

The sample size was calculated using Cochran’s formula for a single proportion, assuming a prevalence of 50%, a 95% confidence level and a 5% margin of error, yielding 384 participants. An additional 10% was added to account for potential non-response, giving a target sample of 422. Multistage stratified proportionate sampling was used across five occupational strata: doctors, nursing staff, allied health professionals, administrative staff and support staff. The sampling frame comprised an estimated 3,415 eligible staff. The staff population was stratified into five occupational groups, and the sample was allocated proportionately across the strata. Participants were subsequently selected through systematic sampling using departmental staff lists (online supplemental file 1).

### Study Instrument

The research team developed a structured questionnaire, which interviewers administered. It comprised six sections covering sociodemographic characteristics, occupational characteristics, the prevalence and patterns of medically certified sickness absence, medical causes, psychosocial factors, and institutional and policy-related factors. The questionnaire was pretested among 21 staff (approximately 5% of the target sample) to assess clarity, acceptability, response burden and completion time. Internal consistency was assessed using Cronbach’s alpha for the job stress and workplace support scales, with values ≥0.70 considered acceptable. The questionnaire was revised following pretesting, and pilot data were excluded from the final analysis.

### Variables and measurement

The primary outcome was medically certified sickness absence, defined as self-reported receipt of at least one medical certificate from the staff clinic by a qualified health professional for illness during the preceding 12 months (yes/no). Explanatory variables were grouped into sociodemographic characteristics (age, sex and marital status) and occupational characteristics (staff category, duration of employment at UNTH, work schedule, weekly working hours, sleep duration, and history of work-related injury or occupational exposure). Work-related injury or occupational exposure was assessed using the questionnaire item, “History of work-related injury or occupational exposure,” with responses recorded as yes or no. No specific recall period was specified; therefore, the variable reflects participants’ self-reported history rather than exposure within a defined timeframe; psychosocial factors (perceived occupational stress, job satisfaction and workplace social support); and institutional factors (perceived ease of obtaining a medical certificate and perceived adequacy of the sick-leave policy).

Presenteeism was defined as working while ill at least once during the preceding 12 months because sick leave could not be taken and was categorised as never, occasionally or frequently. The research team assessed perceived occupational stress and workplace social support using six-item scales. Each scale had a possible score range of 6–30, with higher scores indicating greater perceived occupational stress or workplace social support, respectively. Internal consistency was acceptable, with Cronbach’s alpha values of 0.77 for job stress and 0.80 for workplace support. All variables were assessed using the same interviewer-administered questionnaire across occupational categories.

### Data Collection

Eligible staff were approached individually at their workplaces. The study purpose, procedures, confidentiality, voluntary participation and right to withdraw were explained using a participant information sheet. Following informed consent, interviewers administered the structured questionnaire and recorded participants’ responses without collecting personal identifiers. To minimise recall bias, the recall period for the primary outcome was restricted to the preceding 12 months, and sickness absence was defined by receipt of a medical certificate rather than self-perceived illness. Anonymity was maintained throughout data collection.

### Statistical analysis

Data were analysed using IBM SPSS Statistics version 27.0 (IBM Corp., Armonk, NY, USA). Categorical variables were summarised as frequencies and percentages, while continuous variables were presented as means and standard deviations. Bivariate associations were assessed using Pearson’s chi-square test for categorical variables and independent-samples t-tests for continuous variables. Variables with bivariate p-values below 0.20 were considered for multivariable binary logistic regression. Selected categorical variables were grouped into conceptually meaningful categories to limit model complexity. Age group, employment status and cadre level were excluded because of conceptual overlap with employment duration and staff category (Spearman ρ = 0.728, *p* < 0.001). Sleep duration, perceived misuse of medical certificates and perceived adequacy of the sick-leave policy were not retained in the primary model to maintain parsimony. The final model included seven predictor degrees of freedom across 67 outcome events (9.6 events per predictor degree of freedom). Adjusted odds ratios (AORs) with 95% confidence intervals (CIs) were reported. Model assessment included the omnibus test, Nagelkerke R² and the Hosmer–Lemeshow goodness-of-fit test.

Sensitivity analyses assessed the stability of the primary findings. These included Firth penalised likelihood regression, restricting analysis to participants employed for at least 12 months, categorising employment duration into three groups, excluding respondents unsure about certificate accessibility, and excluding respondents whose reported sickness absence was attributed to injury or surgery. Additional models adjusted for age group and, separately, sleep duration, perceived misuse of medical certificates and perceived adequacy of the sick-leave policy. Statistical significance was set at p < 0.05.

## Results

All 422 selected staff who were eligible and present on the day agreed to participate and completed the questionnaire. Staff who were absent on the day were not followed up. Figure 1 shows the participant selection process.

**Figure 1.**
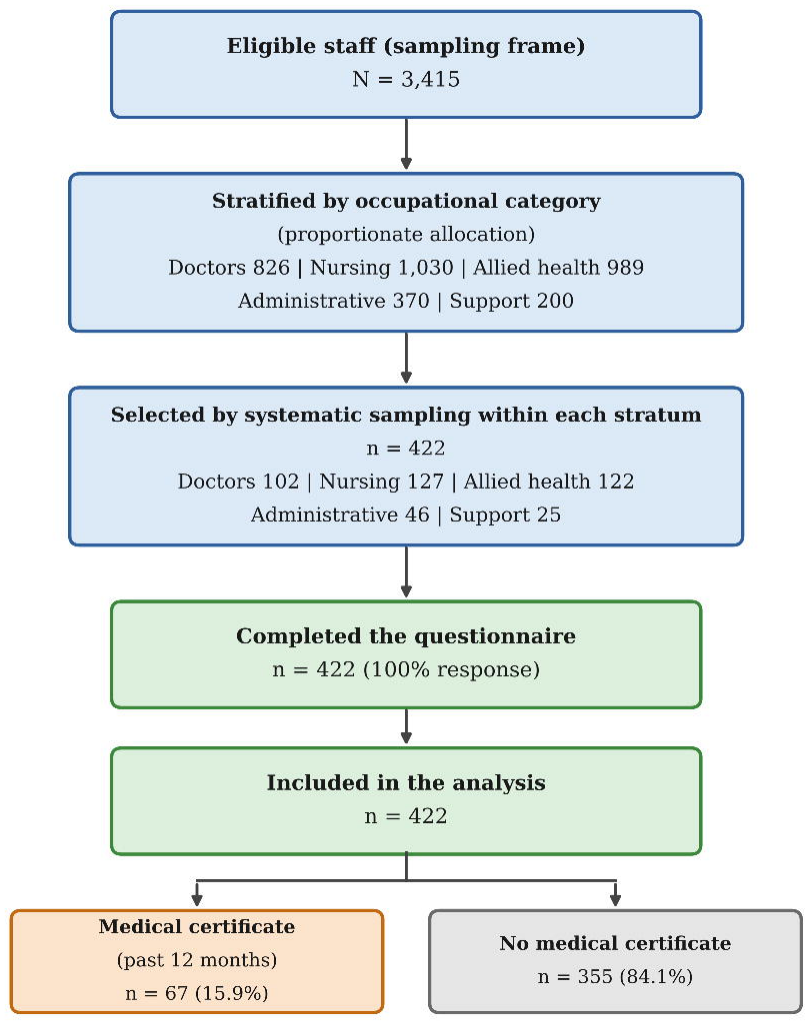
Flow diagram of participant selection. Of 3,415 staff in the sampling frame, 422 were selected by proportionate stratified systematic sampling across five occupational strata (doctors 102, nursing staff 127, allied health professionals 122, administrative staff 46, support staff 25). All 422 completed the questionnaire (100% response) and were analysed; 67 (15.9%) had received a medical certificate in the preceding 12 months.

### Characteristics of participants (n = 422)

Table 1 presents respondents’ characteristics. Most participants were female (60.0%) and aged 29 years or younger (47.6%). Clinical staff accounted for 82.5% of respondents, with nurses, allied health professionals and doctors constituting the largest professional groups. Half of the respondents worked rotating shifts (50.0%), and nearly two-thirds worked 40–49 hours per week (64.5%). 66.3% reported mild to moderate occupational stress, while 55.0% reported being satisfied or very satisfied with their jobs. Work-related injury or occupational exposure was reported by 11.6%. The full distribution of these characteristics is in (online supplemental file 2).

**Table 1.**
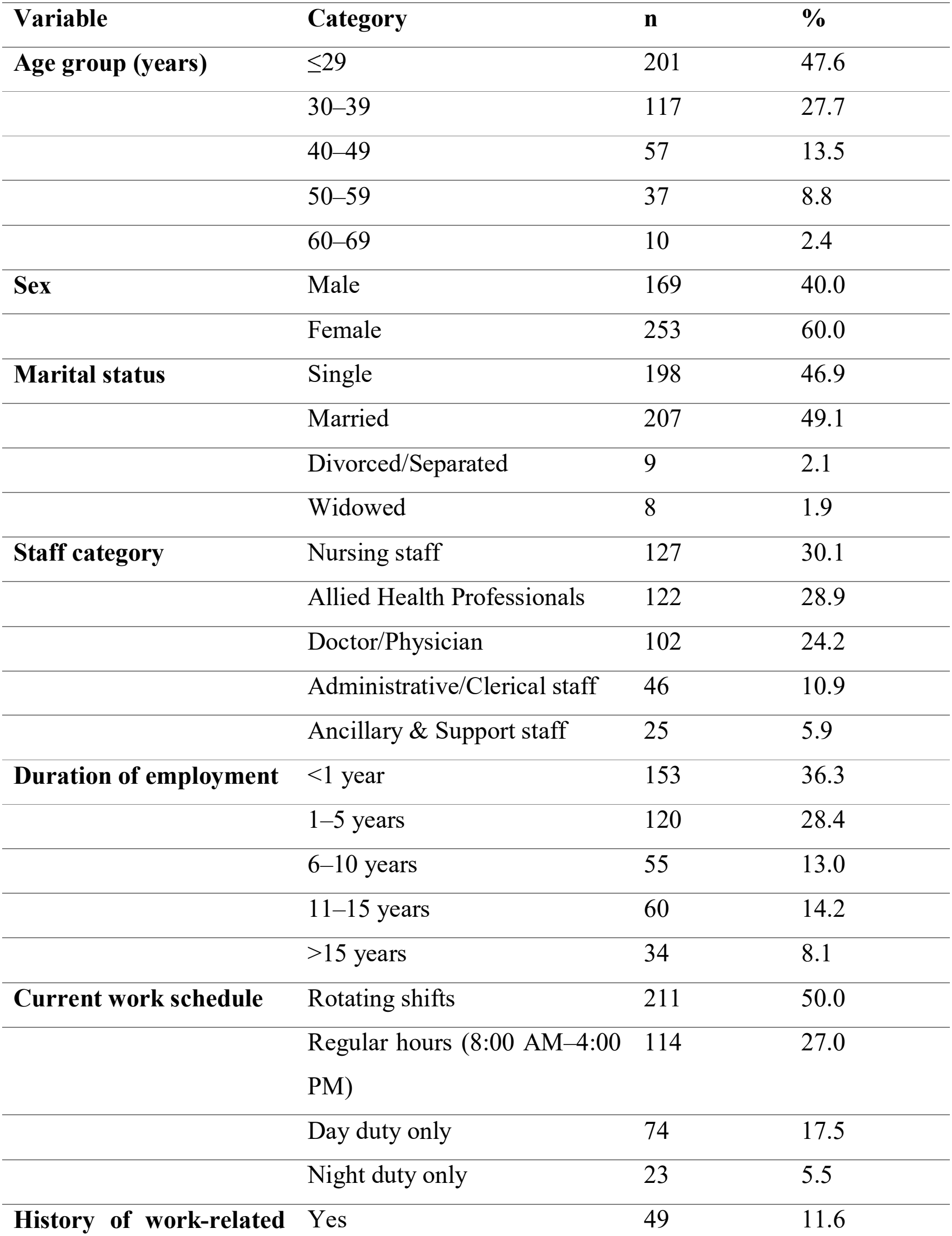
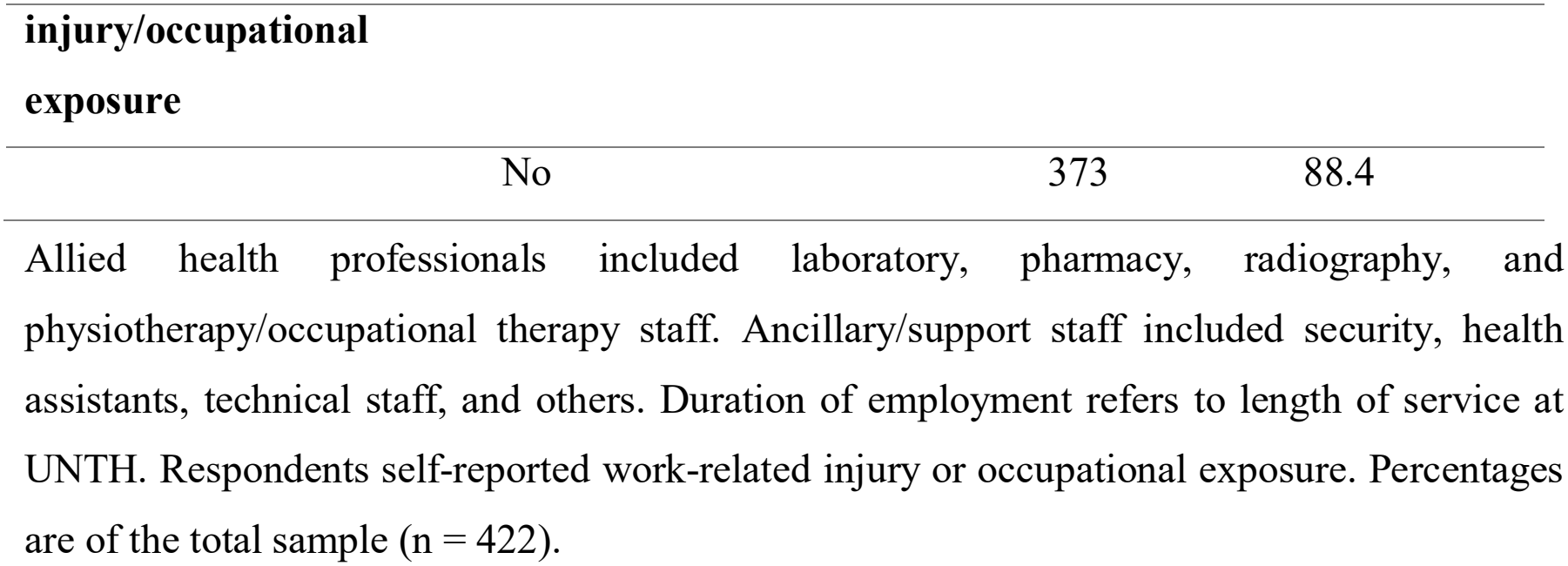
Characteristics of participants (n = 422)

### Prevalence, patterns and medical causes of medically certified sickness absence

Overall, 67 of 422 respondents (15.9%) reported receiving at least one medical certificate for sickness absence in the preceding 12 months. Among these 67 respondents, 28 (41.8%) reported a most recent absence of 2–3 days, while 28 (41.8%) also reported a total of 2–3 workdays missed. Seven respondents (10.4%) reported recurrent absence for the same illness. Malaria and other infectious illnesses were the most frequently reported causes of medically certified sickness absence (45/67, 67.2%), followed by musculoskeletal disorders (25/67, 37.3%) and gastrointestinal illnesses (16/67, 23.9%). Multiple causes could be reported. Twelve respondents (2.8%) reported a pre-existing chronic medical condition; musculoskeletal disorders were the most frequently reported (7/12, 58.3%) (Table 2).

**Table 2.** Prevalence, patterns and medical causes of medically certified sickness absence among respondents.

| **Variable** | **Category** | **n** | **%** |
|---|---|---|---|
| **Receipt of medical excuse certificate in the preceding 12 months (n = 422)** | Yes | 67 | 15.9 |
|  | No | 355 | 84.1 |
| **Duration of most recent medical excuse (N = 422)** | Not applicable | 355 | 84.1 |
|  | 1 day | 26 | 6.2 |
|  | 2–3 days | 28 | 6.6 |
|  | ≥4 days | 13 | 3.1 |
| **Total workdays missed (n = 422)** | Not applicable | 355 | 84.1 |
|  | 1 day | 16 | 3.8 |
|  | 2–3 days | 28 | 6.6 |
|  | 4–7 days | 16 | 3.8 |
|  | >7 days | 7 | 1.7 |
| **Recurrent illness requiring a medical excuse (n = 422)** | Not applicable | 355 | 84.1 |
|  | No | 60 | 14.2 |
|  | Yes | 7 | 1.7 |
| **Medical causes of absenteeism (n = 67) \*** | Malaria and Infectious illnesses | 45 | 67.2 |
|  | Musculoskeletal disorders | 25 | 37.3 |
|  | Gastrointestinal illnesses | 16 | 23.9 |
|  | Injury/surgery | 12 | 17.9 |
|  | Stress-related conditions | 11 | 16.4 |
|  | Cardiovascular diseases | 9 | 13.4 |
|  | Skin diseases | 5 | 7.5 |
|  | Gynaecological conditions | 3 | 4.5 |
| **Presence of a chronic medical condition (n = 422)** | Yes | 12 | 2.8 |
|  | No | 410 | 97.2 |
| **Type of chronic medical condition (n = 12) \*** | Musculoskeletal disorders | 7 | 58.3 |
|  | Hypertension | 4 | 33.3 |
|  | Diabetes mellitus | 2 | 16.7 |
|  | Peptic ulcer disease | 1 | 8.3 |
|  | Sickle cell disease | 1 | 8.3 |

Percentages are based on the total sample (n = 422), except for causes and types of chronic condition, which are based on the 67 respondents with a medical excuse and the 12 with a chronic condition, respectively. **\***Multiple responses were allowed; percentages may exceed 100%. Respondents without a medical excuse certificate (n = 355) are not shown under duration, workdays missed or recurrent illness

### Factors associated with medically certified sickness absence

In bivariate analyses, medically certified sickness absence was significantly associated with age group, marital status, employment characteristics, sleep duration, work-related injury or occupational exposure, perceived ease of obtaining a medical certificate, perceived misuse of certificates, presenteeism and workplace support. No significant associations were observed with sex, work schedule, weekly working hours, perceived occupational stress, job satisfaction, workplace safety, adequacy of the sick-leave policy or job stress score (online supplementary file 3). In the adjusted analysis, work-related injury or occupational exposure (AOR 6.17, 95% CI 2.88–13.20), employment duration greater than five years (AOR 3.78, 95% CI 1.78–8.02) and non-clinical staff category (AOR 3.32, 95% CI 1.62–6.81) were independently associated with higher odds of medically certified sickness absence. Respondents unsure about the ease of obtaining a medical certificate had lower odds than those who rated the process as easy, moderate, or difficult (AOR 0.17, 95% CI 0.03–0.81). After adjustment, marital status, presenteeism, and workplace support were not independently associated with the outcome (Table 3).

**Table 3.**
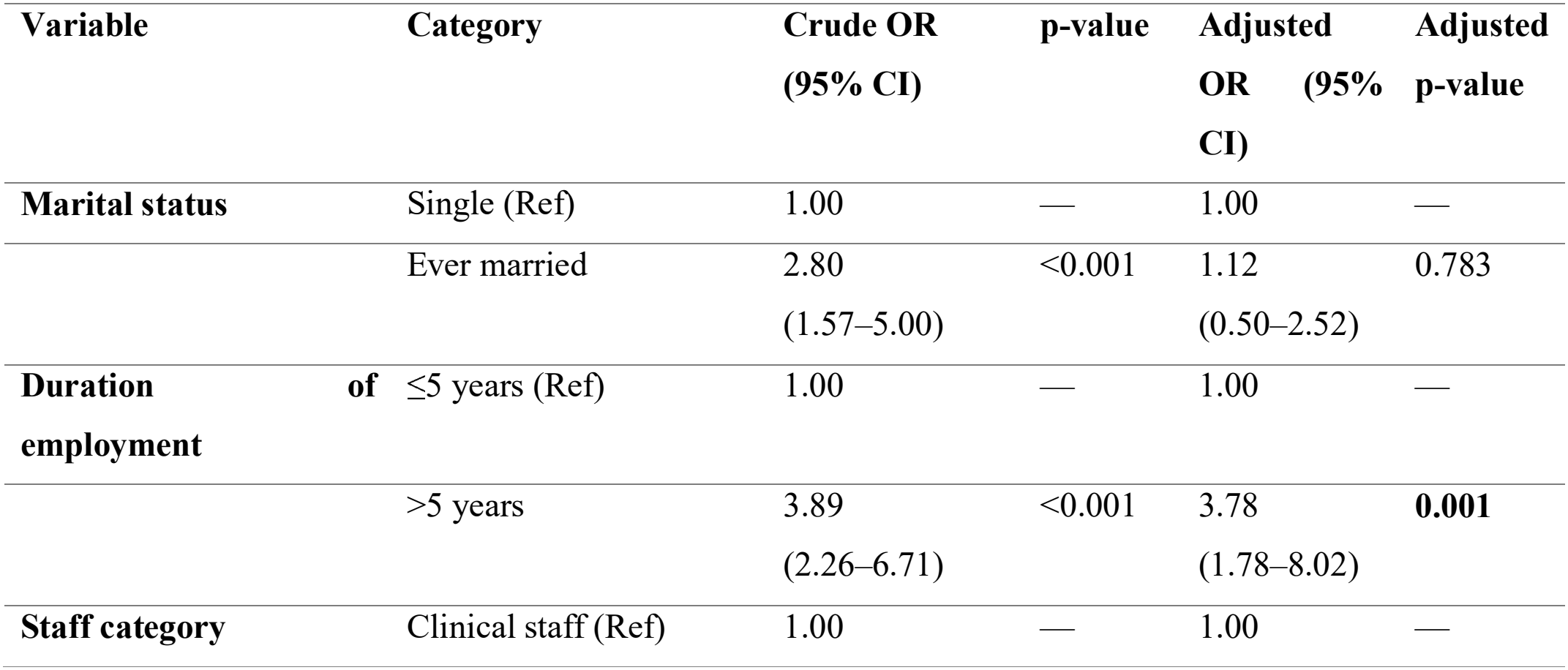
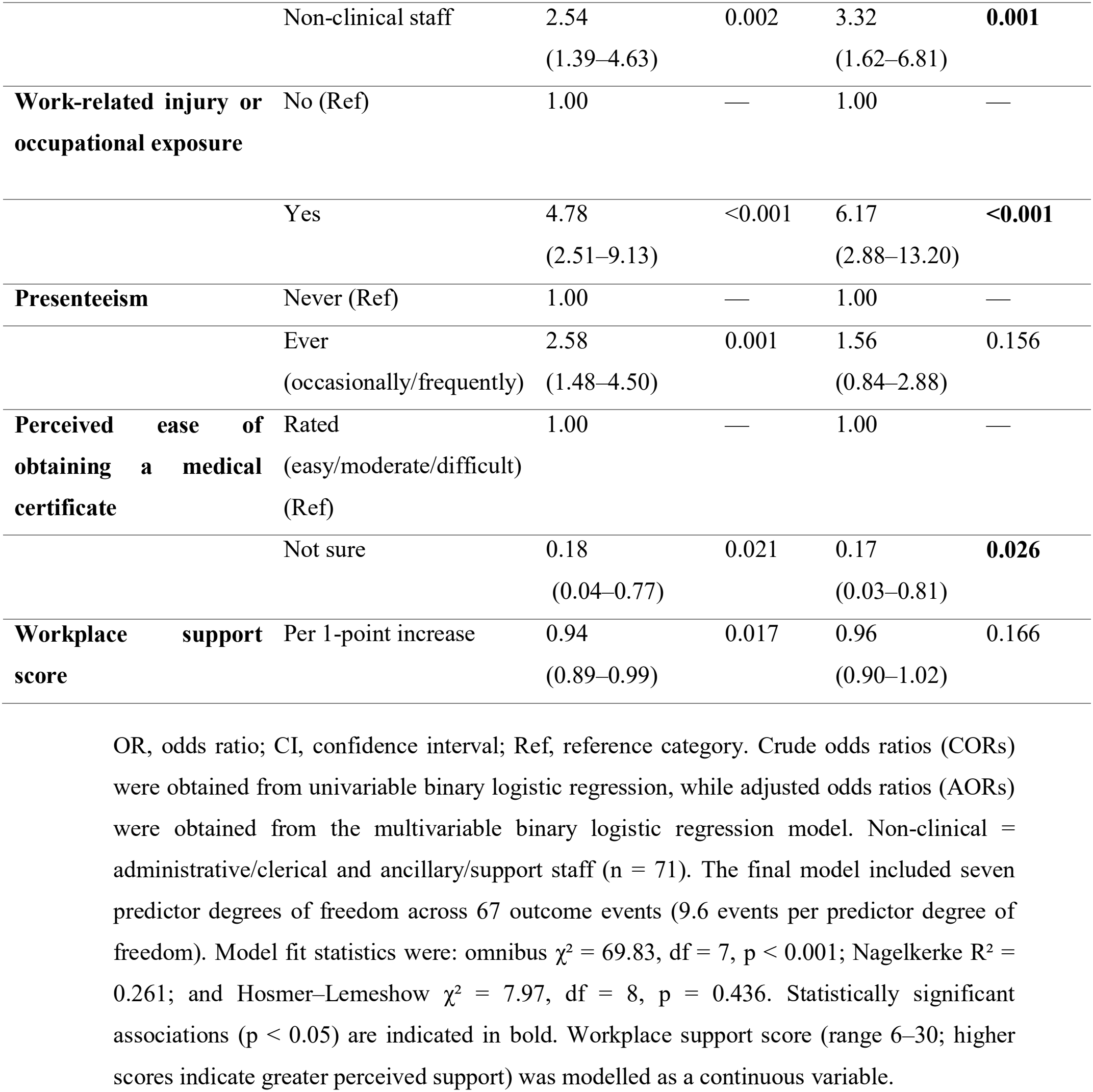
Univariate and Multivariable Logistic Regression of Factors Associated with Medically Certified Sickness Absence (N = 422)

### Sensitivity analyses

Sensitivity analyses generally supported the primary findings (online supplementary file 4). Firth penalised likelihood regression produced estimates broadly similar to those from standard maximum-likelihood regression. The associations with employment duration, non-clinical staff category and work-related injury or occupational exposure persisted when the analysis was restricted to staff employed for at least 12 months, when employment duration was categorised into three groups, and when age or additional occupational and institutional variables were included. These associations also persisted after excluding respondents who were unsure about certificate accessibility. When the 12 respondents whose reported sickness absence was attributed to injury or surgery were excluded, the associations remained statistically significant, including that for work-related injury or occupational exposure (AOR 5.29, 95% CI 2.33–12.00).

### Presenteeism and suggested strategies for reducing absenteeism

Nearly half of respondents had worked while ill at least once because they could not take sick leave, most commonly citing fear of disciplinary action, concern for patients, fear of salary deduction, and supervisor pressure. The most frequently suggested strategies to reduce absenteeism were improved supervision, adequate staffing, and better regulation, although 39.8% of respondents offered no suggestions (Table 4).

**Table 4.** Working while ill, reasons, and suggested strategies for reducing absenteeism.

| Variable | Category | n | % |
|---|---|---|---|
| **Frequency of working while ill (n=422)** | Never | 213 | 50.5 |
|  | Occasionally | 187 | 44.3 |
|  | Frequently | 22 | 5.2 |
| **Reason for working while ill (n=209)\*** | Fear of disciplinary action | 134 | 64.1 |
|  | Concern for patients | 125 | 59.8 |
|  | Fear of salary deduction | 120 | 57.4 |
|  | Pressure from supervisor | 112 | 53.6 |
|  | Heavy workload/no replacement | 44 | 21.1 |
| **Suggested strategy for reducing absenteeism (n=422)** | No idea | 168 | 39.8 |
|  | Better supervision/penalties/check-ups | 90 | 21.3 |
|  | Adequate staffing | 70 | 16.6 |
|  | Better regulation | 69 | 16.4 |
|  | Salary increment | 17 | 4.0 |
|  | Better staff health support | 8 | 1.9 |

\*Multiple responses were allowed for reasons for working while ill (n = 209 respondents who had worked while ill); percentages are of that subgroup and may exceed 100%. Suggested strategies were single responses; percentages sum to 100%.

## Discussion

This study found a 12-month prevalence of medically certified sickness absence of 15.9% among staff of the University of Nigeria Teaching Hospital (UNTH), Ituku-Ozalla. This was lower than the 21.0% self-reported sickness absence among health workers in a tertiary hospital in southwestern Nigeria 14, as well as the 31.5%, 41.7%, and 49.1% estimates reported among health workers in Belo Horizonte, southern Brazil, and Malaysian nurses ^2,7,31^. These comparisons should be interpreted cautiously because the studies differed in their definitions, recall periods and methods of measuring sickness absence. Higher estimates reported in Enugu primary care and Sokoto included absence for any reason and are therefore not directly comparable with medically certified sickness absence ^21,25^. The observed prevalence may also underestimate the burden of illness if staff continue working while unwell rather than taking certified leave.

The causes of certified absence provide further insight into this burden. Malaria and other infectious illnesses were the leading reported causes of medically certified sickness absence (67.2%), consistent with findings from southwestern Nigeria and Sokoto, where malaria was also a major contributor to sickness absence ^13,21^. Musculoskeletal disorders were the second most common cause (37.3%), potentially reflecting occupational demands such as prolonged standing, repetitive tasks and manual handling of patients. Stress-related conditions accounted for 16.4% of reported causes, highlighting the relevance of psychosocial health in hospital workforces. These findings support the need for occupational health interventions addressing both infectious and non-communicable health risks among hospital staff. Most certified absences in this study were short, with about four in five lasting one to three days, and recurrent absences were uncommon. This is broadly consistent with findings from Brazil, where most sick leaves lasted less than 10 days, and most workers had only one episode per year ^16^. Although short absences may have less effect on individual workers, repeated episodes can disrupt patient care, increase colleagues’ workload, and affect service continuity. This is particularly important in hospitals where staffing levels are already limited. The findings therefore support the need for preventive occupational health measures, particularly infection prevention, safe patient handling and early management of common illnesses.

Several demographic and occupational factors were associated with medically certified sickness absence in the bivariate analysis, although fewer remained significant after adjustment. The higher prevalence among staff aged 30–39 years may reflect the competing demands of work, career development and family responsibilities during this stage of life. Married staff also had a higher prevalence than single staff (23.7% vs 9.1%), consistent with findings from Lebanon ^12^. However, neither age nor marital status remained independently associated with certified absence after adjustment, suggesting that their crude associations may partly reflect differences in occupational characteristics. Non-clinical staff had higher odds of medically certified sickness absence than clinical staff (AOR 3.32, 95% CI 1.62–6.81). This may reflect differences in job demands, working conditions and access to workplace health resources, although these mechanisms were not directly examined in this study. Staff employed at UNTH for more than five years also had higher odds of certified absence (AOR 3.78, 95% CI 1.78–8.02). Longer employment may involve greater cumulative exposure to occupational demands and health risks, although the cross-sectional design does not establish this explanation.

A history of work-related injury or occupational exposure was strongly associated with medically certified sickness absence (AOR 6.17, 95% CI 2.88–13.20). The finding highlights the need to understand how injuries occur in this workforce and to strengthen injury reporting, follow-up and prevention; the specific interventions needed were not examined here. However, 12 of the 67 respondents with certified absence attributed their absence to injury or surgery. When these 12 respondents were excluded from the analysis, the association between work-related injury or occupational exposure and certified sickness absence remained statistically significant (AOR 5.29, 95% CI 2.33–12.00). This suggests that the observed association was not explained solely by those injury- or surgery-related absences, although the restricted-sample analysis should be interpreted cautiously. This finding is consistent with evidence identifying occupational injuries and musculoskeletal conditions as important contributors to sickness absence among healthcare workers ^32–34^. Such exposures may cause illness or injury requiring medical attention, recovery time, or temporary work restrictions.

The psychosocial findings provide further insight into how illness may be managed at work. Perceived occupational stress and workplace support were not independently associated with medically certified sickness absence after adjustment. Although respondents with a medical certificate had lower mean workplace support scores than those without (20.0 vs 21.3), this association was attenuated in the adjusted model (AOR 0.96, 95% CI 0.90–1.02). This suggests that workplace support may be related to other occupational characteristics, although the cross-sectional design limits interpretation. An institutional factor that remained associated with certified absence was perceived accessibility of medical certification. Respondents unsure about the ease of obtaining a medical certificate had lower odds of certified absence than those who rated the process as easy, moderate, or difficult (AOR 0.17, 95% CI 0.03–0.81). This finding should be interpreted cautiously because only two respondents in the unsure category reported certified absence. Uncertainty may reflect limited familiarity with the certification process among staff who had not previously needed medical leave, rather than a genuinely lower likelihood of illness or absence. Clear communication about medical certification and sick-leave procedures may therefore be important.

Presenteeism was common, with nearly half of respondents (49.5%) reporting that they had worked while ill because they could not take sick leave. This was comparable to the 48.1% reported among hospital support workers in Thailand ^35^. Common reasons included fear of disciplinary action (64.1%), concern for patients (59.8%), fear of salary deduction (57.4%) and pressure from supervisors (53.6%). These findings are consistent with reports from other settings ^29,36,37^. Although presenteeism was associated with certified sickness absence in the bivariate analysis, it was not independently associated after adjustment (AOR 1.56, 95% CI 0.84–2.88). The two outcomes may represent related but distinct responses to illness; however, their shared 12-month recall period limits conclusions about the temporal relationship. Nevertheless, the high prevalence of working while ill is important, particularly because infectious illnesses were the leading reported cause of certified absence. Working while infectious may expose patients and colleagues to infection, while illness may also impair concentration and work performance ^29,36,37^. These findings suggest that hospital workforce policies should address both sickness absence and presenteeism by enabling staff to take medically necessary leave without fear of disciplinary action or financial penalty.

### Policy and practice implications

These findings have implications for hospital workforce management. Records of certified sickness absence alone may underestimate how illness affects staff; occupational health units should therefore monitor presenteeism alongside certified absence. The reported fear of disciplinary action, salary deductions, and supervisor pressure highlights the need for policies that protect staff who take medically necessary leave. Adequate staffing and appropriate cover arrangements are also important, particularly given concerns about workload and the lack of replacement staff. Clear communication about medical certification and sick-leave procedures may help staff who are unfamiliar with the process. Given the predominance of infectious illnesses among reported causes of certified absence, measures that enable symptomatic staff to stay away from work when medically necessary are also important for protecting patients and colleagues.

### Study Limitations

This study has several limitations. First, its cross-sectional design limits the ability to establish temporal or causal relationships between the identified factors and medically certified sickness absence. Second, the outcome and some explanatory variables, including presenteeism, sleep duration and reasons for working while ill, were self-reported and may be affected by recall and social desirability bias. Third, staff absent on the day of data collection, including those currently on sick leave, were not interviewed, so prevalence is likely underestimated. Additionally, 36.3% of respondents had been employed at UNTH for less than 12 months, although the outcome was assessed over a 12-month recall period. These respondents therefore had less employment exposure during the recall window, which may have influenced the observed association with employment duration. In a sensitivity analysis restricted to staff employed for at least 12 months (269 participants, 56 events), the association with employment duration persisted (AOR 3.48, 95% CI 1.52–7.95), although the estimate for work-related injury or occupational exposure was attenuated (AOR 3.50, 95% CI 1.44–8.48).

Although the final regression model included seven predictor degrees of freedom across 67 outcome events, the relatively small number of events may have produced imprecise estimates for some associations; nevertheless, Firth penalised regression produced estimates broadly similar to those of the primary model. Finally, the study was conducted in a single tertiary hospital, which may limit the generalisability of the findings to other healthcare settings. Further multicentre longitudinal studies incorporating routinely collected sickness absence records are needed to clarify temporal relationships and improve understanding of the burden and determinants of sickness absence among healthcare workers.

## Conclusion

The 12-month prevalence of medically certified sickness absence among UNTH staff was 15.9%, with most episodes being short and commonly attributed to malaria and other infectious illnesses, musculoskeletal disorders and gastrointestinal conditions. Nearly half of respondents (49.5%) reported working while ill, highlighting that certified sickness absence alone may not capture the full burden of ill health among hospital staff. Work-related injury or occupational exposure, employment duration greater than five years and the non-clinical staff category were independently associated with higher odds of medically certified sickness absence. Strengthening occupational safety, infection prevention, access to occupational health services and clear, supportive sick-leave procedures may help protect staff health and workforce availability. Because hospital staff are central to health-system capacity and, when infectious, can transmit illness to patients, understanding both certified absence and working while ill matters for health-system resilience.

## Supporting information

STROBE Checklist

## Data Availability

The anonymised dataset and statistical syntax supporting this study are available online

## Abbreviations

HREC: Health Research Ethics Committee
ILO: International Labour Organisation
LMICs: Low- and Middle-Income Countries
MCs: Medical Certificates
MeSH: Medical Subject Headings
SPSS: Statistical Package for the Social Sciences
UNTH: University of Nigeria Teaching Hospital

## Declarations

## Ethics approval and consent to participate

The Health Research Ethics Committee (HREC) at the University of Nigeria Teaching Hospital, Ituku-Ozalla, approved this study protocol under Reference No.: UNTH/HREC/2026/04/4027. The study followed the Declaration of Helsinki (2013 revision) and Good Clinical Practice (GCP). Participation was voluntary, with written informed consent documented on an HREC-approved form. Questionnaires were anonymised using numeric codes, and no identifying information was collected or reported.

## Consent for publication

Not applicable.

## Availability of Data and Materials

The anonymised dataset and statistical syntax supporting this study are available at https://doi.org/10.6084/m9.figshare.35439334. The completed STROBE checklist is provided as a supplementary file.

## Authors’ Contributions

COE and CNE conceptualised and designed the study. CJA drafted the introduction, OJA drafted the literature review, and EKA drafted the methodology. CJA, OJA, EKA, and ELA collected the data. ELA developed and pretested the questionnaire, obtained ethical approval, performed the data analysis, drafted the discussion and coordinated manuscript preparation. CJA, OJA, EKA, and ELA contributed to the conclusions, recommendations, and manuscript proofreading. COE and CNE supervised the study, provided academic guidance, critically reviewed the work, and approved the final manuscript. All authors read and approved the final manuscript.

## Acknowledgement

The authors thank all healthcare workers who participated in this survey and all individuals who assisted with questionnaire distribution and data collection.

## Reference

1. Kisakye AN, Tweheyo R, Ssengooba F, Pariyo GW, Rutebemberwa E, Kiwanuka SN. Regulatory mechanisms for absenteeism in the health sector: a systematic review of strategies and their implementation. J Healthc Leadersh. 2016 Nov;8:81–94. doi:10.2147/JHL.S107746. PubMed PMID: 29355189.

2. Saruan NAM, Yusoff HM, Fauzi MFM, Puteh SEW, Robat RM, Mat Saruan NA, et al. Unplanned absenteeism: The role of workplace and non-workplace stressors. Int J Environ Res Public Health. 2020 Aug 24;17(17):1–16. doi:10.3390/ijerph17176132

3. Shyam B R. Employee Absenteeism: A Mildly Deviant Workplace Behaviour: A Case Study of Zenith Textiles (A Unit of Zenith Exports Ltd., Nanjangud). Int J Latest Technol Eng Manag Appl Sci [Internet]. 2020 May 1;9(5):24–7. Available from: https://www.researchgate.net/publication/377729147_Employee_Absenteeism

4. Izadi N. The Trend of Sickness Absenteeism among Health Care Workers. Public Heal Open Access. 2020;4(1). doi:10.23880/phoa-16000150

5. Desmeules F, Braën C, Lamontagne M, Dionne CE, Roy JS. Determinants and predictors of absenteeism and return-to-work in workers with shoulder disorders. Work A J Prev Assess Rehabil. 2016 Sep 27;55(1):101–13. doi:10.3233/WOR-162379

6. International Labour Organisation. Occupational safety and health [Internet]. 2023 [cited 2026 Mar 25]. Nearly 3 million people die of work-related accidents and diseases. Available from: https://www.ilo.org/resource/news/nearly-3-million-people-die-work-related-accidents-and-diseases

7. Paiva LG de, Dalmolin G de L, Santos WM dos. Sickness absence among health care workers in a hospital in southern Brazil. Rev Bras Med do Trab. 2020;18(04):399–406. doi:10.47626/1679-4435-2020-521

8. Onwujekwe O, Odii A, Agwu P, Orjiakor C, Ogbozor P, Hutchinson E, et al. Exploring health-sector absenteeism and feasible solutions □ : evidence from the primary healthcare level in Enugu, South East Nigeria. Anti-Corruption Evid Res Consort [Internet]. 2019;(September):1–48. Available from: https://ace.soas.ac.uk/publication/exploring-health-sector-absenteeism-and-feasible-solutions-evidence-from-the-primary-healthcare-level-in-enugu/

9. Odii A, Onwujekwe O, Hutchinson E, Agwu P, Orjiakor CT, Ogbozor P, et al. Absenteeism in primary health centres in Nigeria: leveraging power, politics and kinship. BMJ Glob Heal. 2022 Dec 7;7(12):e010542–e010542. doi:10.1136/bmjgh-2022-010542

10. Berhan Z, Malede A, Gizeyatu A, Sisay T, Lingerew M, Kloos H, et al. Prevalence and associated factors of needle stick and sharps injuries among healthcare workers in northwestern Ethiopia. PLoS One. 2021;16(9 September):1–17. doi:10.1371/journal.pone.0252039

11. Gbeti C, Abasimi E, Mutaru AM, Wumbei A. Perceived Risk Factors of Work-Related Musculoskeletal Disorders Among Nurses and Midwives in Northern Ghana: An Exploratory Mixed-Method Study. Int J Africa Nurs Sci. 2026;24:100977. doi:10.1016/j.ijans.2026.100977

12. Sakr CJ, Fakih LM, Musharrafieh UM, Khairallah GM, Makki MH, Doudakian RM, et al. Absenteeism Among Healthcare Workers: Job Grade and Other Factors That Matter in Sickness Absence. Int J Environ Res Public Health. 2025 Jan 20;22(1):127. doi:10.3390/ijerph22010127. PubMed PMID: 39857580.

13. Ajayi PO, Olanrewaju TM, Ipinnimo TM, Akinwumi AF, Esan DT, Fakayode LA, et al. Prevalence and Determinants of Sickness Absenteeism among Healthcare Workers in a Tertiary Hospital in Southwestern Nigeria. Int J Occup Saf Heal. 2024 Jan 9;14(1):134–43. doi:10.3126/ijosh.v14i1.56461

14. Mollazadeh M, Saraei M, Mehrdad R, Izadi N. Sickness absenteeism of Healthcare Workers in a Teaching Hospital. Hosp Pract Res. 2018;3(1):6–10. doi:10.15171/hpr.2018.02

15. Munyaneza E, Rusingiza EK, Rugwizangoga B, Munyarugerero M, Mukarugema D, Gasasira JD, et al. Employee absenteeism at the University Teaching Hospital of Kigali in Rwanda, 2020. Rwanda Public Heal Bull. 2024;5(4):52–61. doi:10.4314/rphb.v5i4.7

16. Pozzer D, Luzardo AR, d’Arc Lyra Batista J, Barbato PR. Sickness absenteeism among health care workers in the municipal public service of Chapecó-SC, in the period 2015-2018. Rev Bras Med do Trab. 2024;22(1):1–9. doi:10.47626/1679-4435-2022-962

17. Ferreira AG, Lopes MRC, Borba AK de OT, Marques AP de O, Alves FAP, Lima BC de C. Factors associated with absenteeism in elderly nursing workers. Rev Gauch Enferm. 2022;43:1–10. doi:10.1590/1983-1447.2022.20210063.en

18. Sukhee E, Sovd T, Khaltar UO, Hamajima N, Sereenen E, Davaakhuu N, et al. Sickness absence among employees of healthcare organisations in the public sector in Mongolia: A cross-sectional study. J Occup Health. 2023;65(1):1–11. doi:10.1002/1348-9585.12390

19. Kaburi BB, Bio FY, Kubio C, Ameme DK, Kenu E, Sackey SO, et al. Psychological working conditions and predictors of occupational stress among nurses, Salaga Government Hospital, Ghana, 2016. Pan Afr Med J. 2019;33:1–15. doi:10.11604/pamj.2019.33.320.16147

20. Nagalingam M, Sasikumar T. Work absenteeism among health assistants in secondary care hospitals, Batticaloa district, Sri Lanka. Int J Adv Res Ideas Innov Technol [Internet]. 2019;5(6):285–9. Available from: https://www.researchgate.net/profile/Mayuran-Nagalingam/publication/338190421_Work_absenteeism_among_health_assistants_in_secondary_care_hospitals_Batticaloa_district_Sri_Lanka/links/5e05f5f0299bf10bc37ce054/Work-absenteeism-among-health-assistants-in-sec

21. Oche M, Oladigbolu R, Ango J, Okafoagu N, Ango U. Work Absenteeism amongst Health Care Workers in a Tertiary Health Institution in Sokoto, Nigeria. J Adv Med Med Res. 2018 Apr 13;26(2):1–9. doi:10.9734/jammr/2018/40467

22. Lin Q, Fu M, Sun K, Liu L, Chen P, Li L, et al. The mediating role of perceived social support on the relationship between lack of occupational coping self-efficacy and implicit absenteeism among intensive care unit nurses: a multicenter cross-sectional study. BMC Health Serv Res. 2024;24(1):1–14. doi:10.1186/s12913-024-11084-y

23. Okeke T, Kassy C, Chime O, Ogugua I, Shu E. The Prevalence and Predictors of Burnout Among Resident Doctors in Enugu State, South East Nigeria: A Mixed Method Study. Niger J Clin Pract. 2024 Sep;27(9):1102–11. doi:10.4103/njcp.njcp_164_24

24. Nechita P, Oroian BA, Schipor PD, Enache AL, Popa MV. The link between work stress, absenteeism, and sickness absence: The impact of burnout on healthcare workers. Bull Integr Psychiatry. 2025;105(2):29–39. doi:10.36219/bpi.2025.2.02

25. Obodoechi DN, Onwujekwe O, McKee M, Angell B, Agwu P, Orjiakor C, et al. Health Worker Absenteeism in Selected Health Facilities in Enugu State: Do Internal and External Supervision Matter? Front Public Heal. 2021 Oct 11;9. doi:10.3389/fpubh.2021.752932 PubMed PMID: 34708020.

26. Ogbozor P, Onwujekwe O, Balabanova D, Odii A, Agwu P, McKee M, et al. The gendered drivers of absenteeism in the Nigerian health system. Health Policy Plan. 2022;37(10):1267–77. doi:10.1093/heapol/czac056

27. Agwu P, Onwujekwe O, Obi U, McKee M, Odii A, Orjiakor C, et al. Targeting systems, not individuals: Institutional and structural drivers of absenteeism among primary healthcare workers in Nigeria. Int J Health Plann Manage. 2024 Mar 10;39(2):417–31. doi:10.1002/hpm.3736. PubMed PMID: 37947450.

28. Lar LA, Ogbeyi OG, Wudiri ZW. Absenteeism among staff of a state specialist hospital in Nigeria. Int Res J Med Med Sci. 2019 Jul;7(3):68–74. doi:10.30918/irjmms.73.19.038

29. Nwosu ADG, Ossai E, Onwuasoigwe O, Ezeigweneme M, Okpamen J. Burnout and presenteeism among healthcare workers in Nigeria: Implications for patient care, occupational health and workforce productivity. J Public health Res. 2021;10(1):1–8. doi:10.4081/jphr.2021.1900

30. Cuschieri S. The STROBE guidelines. Saudi J Anaesth. 2019;13(5):31. doi:10.4103/sja.SJA_543_18

31. Bassi I, Assunção AA, Pimenta AM, Benavides FG, Ubalde-Lopez M. Sickness absence among health workers in Belo Horizonte, Brazil. J Occup Health. 2016;58(2):179–85. doi:10.1539/joh.15-0121-OA

32. Amaro J, Magalhães J, Leite M, Aguiar B, Ponte P, Barrocas J, et al. Musculoskeletal injuries and absenteeism among healthcare professionals—ICD-10 characterisation. PLoS One. 2018;13(12):1–13. doi:10.1371/journal.pone.0207837

33. Demou E, Smith S, Bhaskar A, Mackay DF, Brown J, Hunt K, et al. Evaluating sickness absence duration by musculoskeletal and mental health issues: A retrospective cohort study of Scottish healthcare workers. BMJ Open. 2018;8(1):1–11. doi:10.1136/bmjopen-2017-018085

34. Awosan KJ, Yikawe SS, Oche OM, Oboirien M. Prevalence, perception and correlates of low back pain among healthcare workers in tertiary health institutions in Sokoto, Nigeria. Ghana Med J. 2017;51(4):164–74. doi:10.4314/gmj.v51i4.4

35. Tangchareonsamut J, Wongrathanandha C, Khamsee S, Aekplakorn W. Association of work performance with absenteeism and presenteeism among support workers in a medical school hospital, Thailand. J Heal Res. 2022;36(4):746–55. doi:10.1108/JHR-01-2021-0045

36. Webster RK, Liu R, Karimullina K, Hall I, Amlôt R, Rubin GJ. A systematic review of infectious illness Presenteeism: Prevalence, reasons and risk factors. BMC Public Health. 2019;19(1):1–13. doi:10.1186/s12889-019-7138-x

37. Daniels S, Wei H, Han Y, Catt H, Denning DW, Hall I, et al. Risk factors associated with respiratory infectious disease-related presenteeism: a rapid review. BMC Public Health. 2021;21(1):1–12. doi:10.1186/s12889-021-12008-9

