## Supplemental table 1 for "Prevalence, patterns, and associated factors of medically certified sickness absence among staff of a tertiary hospital in Enugu, Nigeria: a cross-sectional study"

**Supplementary file 1. Proportionate allocation of the sample across occupational strata, UNTH (n = 422)**

Table S1. Staff population, proportionate allocation and achieved sample by stratum

| **Stratum** | **Staff category** | **Staff population (Nh)** | **Proportion (Nh/N)** | **Allocated sample (nh)** | **Achieved sample** |
| --- | --- | --- | --- | --- | --- |
| 1 | Medical doctors | 826 | 0.242 | 102 | 102 |
| 2 | Nursing staff | 1,030 | 0.302 | 127 | 127 |
| 3 | Allied health professionals | 989 | 0.290 | 122 | 122 |
| 4 | Administrative staff | 370 | 0.108 | 46 | 46 |
| 5 | Support staff | 200 | 0.059 | 25 | 25 |
|  | **Total** | **3,415** | **1.000** | **422** | **422** |

Allocated sample nh = (Nh/N) × 422, rounded to the nearest whole number. Allied health professionals comprise medical laboratory (n = 56), pharmacy (n = 26), radiography (n = 26) and physiotherapy/occupational therapy (n = 14) staff. Support staff comprise security (n = 18), health assistants (n = 3), technical staff (n = 3) and others (n = 1). Within each stratum, respondents were selected by systematic sampling with interval k = Nh/nh from the staff nominal roll or, where unavailable, departmental lists or duty rosters. All 422 questionnaires were completed (100% response).
