## Supplemental table 2 for "Prevalence, patterns, and associated factors of medically certified sickness absence among staff of a tertiary hospital in Enugu, Nigeria: a cross-sectional study"

**Supplementary File 2. Full characteristics of hospital staff (n = 422)**

**Table 2A. Sociodemographic characteristics**

| Variable | Category | n | % |
| --- | --- | --- | --- |
| Age group (years) | ≤29 | 201 | 47.6 |
|  | 30–39 | 117 | 27.7 |
|  | 40–49 | 57 | 13.5 |
|  | 50–59 | 37 | 8.8 |
|  | 60–69 | 10 | 2.4 |
| Sex | Male | 169 | 40.0 |
|  | Female | 253 | 60.0 |
| Marital status | Single | 198 | 46.9 |
|  | Married | 207 | 49.1 |
|  | Divorced/Separated | 9 | 2.1 |
|  | Widowed | 8 | 1.9 |
| Educational qualification | Primary education | 3 | 0.7 |
|  | Secondary education | 29 | 6.9 |
|  | OND/NCE | 12 | 2.8 |
|  | HND/Bachelor's degree | 343 | 81.3 |
|  | Postgraduate degree | 35 | 8.3 |

**Table 2B. Occupational characteristics**

| Variable | Category | n | % |
| --- | --- | --- | --- |
| Employment status | Permanent | 206 | 48.8 |
|  | Temporary | 175 | 41.5 |
|  | Contract | 41 | 9.7 |
| Job category | Clinical staff | 348 | 82.5 |
|  | Non-clinical staff | 74 | 17.5 |
| Staff category | Nursing staff | 127 | 30.1 |
|  | Allied health professionals | 122 | 28.9 |
|  | Doctor/Physician | 102 | 24.2 |
|  | Administrative/Clerical staff | 46 | 10.9 |
|  | Ancillary and support staff | 25 | 5.9 |
| Cadre level | Junior (Grade 01–06) | 203 | 48.1 |
|  | Intermediate (Grade 07–10) | 121 | 28.7 |
|  | Senior (Grade 12 and above) | 96 | 22.7 |
|  | Consultant/Senior specialist | 2 | 0.5 |
| Duration of employment | <1 year | 153 | 36.3 |
|  | 1–5 years | 120 | 28.4 |
|  | 6–10 years | 55 | 13.0 |
|  | 11–15 years | 60 | 14.2 |
|  | >15 years | 34 | 8.1 |
| Current work schedule | Rotating shifts | 211 | 50.0 |
|  | Regular hours (8:00 AM–4:00 PM) | 114 | 27.0 |
|  | Day duty only | 74 | 17.5 |
|  | Night duty only | 23 | 5.5 |
| Average working hours per week | <40 hours | 109 | 25.8 |
|  | 40–49 hours | 272 | 64.5 |
|  | 50–59 hours | 23 | 5.5 |
|  | >60 hours | 18 | 4.3 |
| Average sleep duration per night | <5 hours | 79 | 18.7 |
|  | 5–6 hours | 262 | 62.1 |
|  | 7–8 hours | 65 | 15.4 |
|  | >8 hours | 16 | 3.8 |
| Perceived occupational stress | Not stressful | 96 | 22.7 |
|  | Mildly stressful | 144 | 34.1 |
|  | Moderately stressful | 136 | 32.2 |
|  | Very stressful | 46 | 10.9 |
| Job satisfaction | Very dissatisfied | 7 | 1.7 |
|  | Dissatisfied | 17 | 4.0 |
|  | Neutral | 166 | 39.3 |
|  | Satisfied | 186 | 44.1 |
|  | Very satisfied | 46 | 10.9 |
| Perceived workplace safety | Always safe | 158 | 37.4 |
|  | Mostly safe | 89 | 21.1 |
|  | Sometimes safe | 146 | 34.6 |
|  | Rarely safe | 18 | 4.3 |
|  | Never safe | 11 | 2.6 |
| Work-related injury or occupational exposure | Yes | 49 | 11.6 |
|  | No | 373 | 88.4 |

*Percentages are of the total sample (n = 422). OND, Ordinary National Diploma; NCE, National Certificate in Education; HND, Higher National Diploma. Grades are Nigerian public-service salary grade levels. Working hours and sleep were self-reported averages.*
