## Supplemental table 3 for "Prevalence, patterns, and associated factors of medically certified sickness absence among staff of a tertiary hospital in Enugu, Nigeria: a cross-sectional study"

**Supplementary File 3. Bivariate associations with medically certified sickness absence (N = 422)**

**Table 3A. Sociodemographic factors**

| Variable | Category | No certificate, n (%) | Certificate, n (%) | Total | χ² | p-value |
| --- | --- | --- | --- | --- | --- | --- |
| Age group (years) | ≤29 | 185 (92.0) | 16 (8.0) | 201 | 19.311 | **<0.001** |
|  | 30–39 | 87 (74.4) | 30 (25.6) | 117 |  |  |
|  | 40–49 | 45 (78.9) | 12 (21.1) | 57 |  |  |
|  | 50–59 | 30 (81.1) | 7 (18.9) | 37 |  |  |
|  | 60–69 | 8 (80.0) | 2 (20.0) | 10 |  |  |
| Sex | Male | 144 (85.2) | 25 (14.8) | 169 | 0.248 | 0.619 |
|  | Female | 211 (83.4) | 42 (16.6) | 253 |  |  |
| Marital status | Single | 180 (90.9) | 18 (9.1) | 198 | 12.861 | **<0.001** |
|  | Ever married | 175 (78.1) | 49 (21.9) | 224 |  |  |
| Educational qualification | Primary education | 3 (100.0) | 0 (0.0) | 3 | 1.568 | 0.815 |
|  | Secondary education | 24 (82.8) | 5 (17.2) | 29 |  |  |
|  | OND/NCE | 11 (91.7) | 1 (8.3) | 12 |  |  |
|  | HND/Bachelor's degree | 289 (84.3) | 54 (15.7) | 343 |  |  |
|  | Postgraduate degree | 28 (80.0) | 7 (20.0) | 35 |  |  |

**Table 3B. Occupational factors**

| Variable | Category | No certificate, n (%) | Certificate, n (%) | Total | χ² | p-value |
| --- | --- | --- | --- | --- | --- | --- |
| Employment status | Permanent | 159 (77.2) | 47 (22.8) | 206 | 14.835 | **<0.001** |
|  | Contract | 36 (87.8) | 5 (12.2) | 41 |  |  |
|  | Temporary | 160 (91.4) | 15 (8.6) | 175 |  |  |
| Staff category (grouped) | Clinical staff | 304 (86.6) | 47 (13.4) | 351 | 9.657 | **0.002** |
|  | Non-clinical staff | 51 (71.8) | 20 (28.2) | 71 |  |  |
| Staff cadre (detailed) | Doctor/Physician | 94 (92.2) | 8 (7.8) | 102 | 15.433 | **0.004** |
|  | Nursing staff | 105 (82.7) | 22 (17.3) | 127 |  |  |
|  | Allied health professionals | 105 (86.1) | 17 (13.9) | 122 |  |  |
|  | Administrative and clerical | 31 (67.4) | 15 (32.6) | 46 |  |  |
|  | Ancillary and support | 20 (80.0) | 5 (20.0) | 25 |  |  |
| Cadre level | Consultant/Senior specialist | 2 (100.0) | 0 (0.0) | 2 | 18.433 | **<0.001** |
|  | Intermediate (Grade 07–10) | 96 (79.3) | 25 (20.7) | 121 |  |  |
|  | Junior (Grade 01–06) | 186 (91.6) | 17 (8.4) | 203 |  |  |
|  | Senior (Grade 12 and above) | 71 (74.0) | 25 (26.0) | 96 |  |  |
| Duration of employment | ≤5 years | 248 (90.8) | 25 (9.2) | 273 | 26.137 | **<0.001** |
|  | >5 years | 107 (71.8) | 42 (28.2) | 149 |  |  |
| Current work schedule | Day duty only | 59 (79.7) | 15 (20.3) | 74 | 2.391 | 0.495 |
|  | Regular hours | 100 (87.7) | 14 (12.3) | 114 |  |  |
|  | Rotating shifts | 176 (83.4) | 35 (16.6) | 211 |  |  |
|  | Night duty only | 20 (87.0) | 3 (13.0) | 23 |  |  |
| Working hours per week | <40 hours | 86 (78.9) | 23 (21.1) | 109 | 3.701 | 0.296 |
|  | 40–49 hours | 232 (85.3) | 40 (14.7) | 272 |  |  |
|  | 50–59 hours | 21 (91.3) | 2 (8.7) | 23 |  |  |
|  | >60 hours | 16 (88.9) | 2 (11.1) | 18 |  |  |
| Sleep per night | <5 hours | 73 (92.4) | 6 (7.6) | 79 | 12.254 | **0.007** |
|  | 5–6 hours | 222 (84.7) | 40 (15.3) | 262 |  |  |
|  | 7–8 hours | 50 (76.9) | 15 (23.1) | 65 |  |  |
|  | >8 hours | 10 (62.5) | 6 (37.5) | 16 |  |  |
| Perceived occupational stress | Not stressful | 86 (89.6) | 10 (10.4) | 96 | 2.989 | 0.393 |
|  | Mildly stressful | 118 (81.9) | 26 (18.1) | 144 |  |  |
|  | Moderately stressful | 112 (82.4) | 24 (17.6) | 136 |  |  |
|  | Very stressful | 39 (84.8) | 7 (15.2) | 46 |  |  |
| Job satisfaction | Very dissatisfied | 6 (85.7) | 1 (14.3) | 7 | 2.941 | 0.568 |
|  | Dissatisfied | 12 (70.6) | 5 (29.4) | 17 |  |  |
|  | Neutral | 143 (86.1) | 23 (13.9) | 166 |  |  |
|  | Satisfied | 156 (83.9) | 30 (16.1) | 186 |  |  |
|  | Very satisfied | 38 (82.6) | 8 (17.4) | 46 |  |  |
| Perceived workplace safety | Always safe | 134 (84.8) | 24 (15.2) | 158 | 4.527 | 0.339 |
|  | Mostly safe | 79 (88.8) | 10 (11.2) | 89 |  |  |
|  | Sometimes safe | 119 (81.5) | 27 (18.5) | 146 |  |  |
|  | Rarely safe | 13 (72.2) | 5 (27.8) | 18 |  |  |
|  | Never safe | 10 (90.9) | 1 (9.1) | 11 |  |  |
| Work-related injury or occupational exposure | No | 326 (87.4) | 47 (12.6) | 373 | 25.817 | **<0.001** |
|  | Yes | 29 (59.2) | 20 (40.8) | 49 |  |  |

**Table 3C. Institutional and policy-related factors**

| Variable | Category | No certificate, n (%) | Certificate, n (%) | Total | χ² | p-value |
| --- | --- | --- | --- | --- | --- | --- |
| Perceived ease of obtaining a certificate | Rated (easy/moderate/difficult) | 304 (82.4) | 65 (17.6) | 369 | 6.648 | **0.010** |
|  | Not sure | 51 (96.2) | 2 (3.8) | 53 |  |  |
| Perceived misuse of certificates | No | 142 (82.1) | 31 (17.9) | 173 | 7.555 | **0.023** |
|  | Yes | 59 (76.6) | 18 (23.4) | 77 |  |  |
|  | Not sure | 154 (89.5) | 18 (10.5) | 172 |  |  |
| Adequacy of sick-leave policy | Yes | 96 (83.5) | 19 (16.5) | 115 | 4.308 | 0.116 |
|  | No | 79 (78.2) | 22 (21.8) | 101 |  |  |
|  | Not sure | 180 (87.4) | 26 (12.6) | 206 |  |  |
| Working while ill (presenteeism) | Never | 192 (90.1) | 21 (9.9) | 213 | 11.661 | **0.001** |
|  | Ever (occasionally/frequently) | 163 (78.0) | 46 (22.0) | 209 |  |  |

**Table 3D. Psychosocial factors (scores; higher scores indicate higher stress or greater support)**

| Score | No certificate, mean ± SD | Certificate, mean ± SD | t | df | p-value |
| --- | --- | --- | --- | --- | --- |
| Job stress score (6 items, range 6–30) | 16.14 ± 4.75 | 16.73 ± 3.80 | 0.970 | 420 | 0.332 |
| Workplace support score (6 items, range 6–30) | 21.27 ± 4.07 | 20.00 ± 4.07 | −2.347 | 420 | **0.019** |

**Supplementary File 3 legend:** Percentages are row percentages, representing the proportion of respondents in each category who received a medical certificate in the preceding 12 months. P-values are from Pearson's chi-square test, except for Table 3D, where independent-samples t-tests were used.

To limit model complexity relative to the number of outcome events, selected categorical variables were collapsed into conceptually meaningful groups before multivariable analysis: marital status (single vs ever married [married, divorced/separated or widowed]); staff category (clinical [doctors, nurses and allied health professionals] vs non-clinical [administrative/clerical and ancillary/support staff]); duration of employment (≤5 vs >5 years); perceived ease of obtaining a certificate (rated [easy, moderate or difficult] vs not sure); and presenteeism (never vs ever [occasionally or frequently]). Age group, employment status and cadre level were not included in the final model because of their conceptual overlap with employment duration and staff category. Sleep duration, perceived misuse of certificates and adequacy of sick-leave policy were excluded to maintain model parsimony. The final model included seven predictor degrees of freedom across 67 outcome events (9.6 events per predictor degree of freedom).

Each score in Table 3D represents the sum of six items scored from 1 to 5. Item E3 of the stress scale ("I feel supported at work when I am ill") was reverse-coded (6 − score) before summation. Cronbach's alpha was 0.77 for the stress scale and 0.80 for the support scale.
