## Supplemental table 4 for "Prevalence, patterns, and associated factors of medically certified sickness absence among staff of a tertiary hospital in Enugu, Nigeria: a cross-sectional study"

**Supplementary File 4. Sensitivity analyses for predictors of medically certified sickness absence**

| Sensitivity analysis | Participants / events | ****Duration of employment aOR (95% CI)**** | Non-clinical staff, aOR (95% CI) | Work-related injury/exposure, aOR (95% CI) |
| --- | --- | --- | --- | --- |
| Primary model (standard maximum likelihood) | 422 / 67 | 3.78 (1.78–8.02) | 3.32 (1.62–6.81) | 6.17 (2.88–13.20) |
| 1. Firth penalised logistic regression | 422 / 67 | 3.59 (1.75–7.69) | 3.24 (1.60–6.57) | 5.90 (2.81–12.52) |
| 2. Restricted to employment duration ≥12 months | 269 / 56 | 3.48 (1.52–7.95) | 2.82 (1.32–6.02) | 3.50 (1.44–8.48) |
| 3. Employment duration categorised as ≤5, 6–10 and >10 years | 422 / 67 | 6–10 years: 3.57 (1.44–8.90); >10 years: 3.90 (1.73–8.79) | 3.29 (1.60–6.79) | 6.15 (2.87–13.17) |
| 4. Excluding respondents unsure about certificate accessibility | 369 / 65 | 3.60 (1.69–7.68) | 3.47 (1.67–7.22) | 4.93 (2.25–10.80) |
| 5. Restricted to participants without injury/surgery-related certificates | 410 / 55 | 5.32 (2.28–12.42) | 3.80 (1.77–8.17) | 5.29 (2.33–12.00) |
| 6. Primary model additionally adjusted for age group | 422 / 67 | 4.56 (1.89–10.97) | 4.06 (1.88–8.78) | 7.83 (3.59–17.10) |
| 7. Primary model additionally adjusted for sleep duration, perceived misuse of certificates and adequacy of sick-leave policy | 422 / 67 | 3.07 (1.42–6.63) | 3.32 (1.54–7.15) | 6.72 (3.07–14.72) |

aOR, adjusted odds ratio; CI, confidence interval. All models were adjusted for marital status, presenteeism, perceived ease of obtaining a medical certificate (except Model 4), and workplace support score. Model 1 used Firth penalised likelihood regression with profile penalised-likelihood confidence intervals. Model 3 used ≤5 years as the reference category. Model 5 excluded the 12 respondents whose reported absence was attributed to injury or surgery. Model 6 additionally adjusted for age group (≤29, 30–39, 40–49 and ≥50 years). Model 7 additionally adjusted for nightly sleep duration, perceived misuse of certificates and perceived adequacy of the sick-leave policy. Confidence intervals excluding 1.0 indicate statistical significance at the 5% level.
