## Supplemental table 5 for "Prevalence, patterns, and associated factors of medically certified sickness absence among staff of a tertiary hospital in Enugu, Nigeria: a cross-sectional study"

### Supplementary File 5. Study Questionnaire

**Study title:** Prevalence, patterns, and associated factors of medically certified sickness absence among staff of the University of Nigeria Teaching Hospital, Enugu, Nigeria: a cross-sectional study.

#### Instructions to respondents

Dear Respondent,

We are conducting a study to assess the prevalence, patterns and factors associated with medically excused absenteeism among staff of the University of Nigeria Teaching Hospital (UNTH), Ituku-Ozalla, Enugu State.

Your participation is voluntary. The information you provide will be treated confidentially and used solely for research purposes. No names or staff identification numbers will be collected, and findings will be presented in aggregate form.

Please read each question carefully and select the response that best represents your experience or opinion. Where instructed, you may select more than one response. Please follow the skip instructions where applicable. There are no right or wrong answers; we are interested in your honest responses.

The questionnaire should take approximately 3–5 minutes to complete.

Thank you for your time and cooperation.

**SECTION A: SOCIODEMOGRAPHIC INFORMATION**

**A1.** Age (years): _______

**A2.** Sex:
☐ Male ☐ Female

**A3.** Marital status:
☐ Single ☐ Married ☐ Divorced/Separated ☐ Widowed

**A4.** Highest educational qualification attained:
☐ Primary education (FSLC)
☐ Secondary education (WAEC/SSCE/GCE)
☐ OND / NCE
☐ HND / Bachelor’s degree (B.Sc./MBBS, etc.)
☐ Postgraduate (M.Sc., MPH, Fellowship, PhD, etc.)

**A5.** Employment status:
☐ Permanent ☐ Contract ☐ Temporary

**SECTION B: OCCUPATIONAL CHARACTERISTICS**

**B1.** Job category:
☐ Clinical staff ☐ Non-clinical staff

**B2.** Staff category:
☐ Doctor/Physician
☐ Nursing staff
☐ Pharmacy staff
☐ Medical laboratory staff
☐ Physiotherapy/Occupational therapy
☐ Radiography

☐ Health assistant
☐ Administrative/Clerical
☐ Technical staff

☐ Security
☐ Others (specify): __________

**B3.** Cadre level:
☐ Junior (Grade level 01–06)
☐ Intermediate (Grade level 07–10)
☐ Senior (Grade level 12 and above)
☐ Consultant / Senior specialist

**B4.** Duration of employment at UNTH:
☐ < 1 year ☐ 1–5 years ☐ 6–10 years ☐ 11–15 years ☐ > 15 years

**B5.** Current work schedule:
☐ Day duty only
☐ Night duty only
☐ Rotating shifts
☐ Regular hours (8am–4pm)

**B6.** Average working hours per week:
☐ < 40 ☐ 40–49 ☐ 50–59 ☐ ≥ 60 hours

**B7.** Average sleep duration per night:
☐ <5 ☐ 5–6 ☐ 7–8 ☐ >8 hours

**B8.** How stressful do you find your job?
☐ Not stressful ☐ Mildly stressful ☐ Moderately stressful ☐ Very stressful

**B9.** Job satisfaction:
☐ Very satisfied ☐ Satisfied ☐ Neutral ☐ Dissatisfied ☐ Very dissatisfied

**B10.** Perception of workplace safety:
☐ Always safe ☐ Mostly safe ☐ Sometimes safe ☐ Rarely safe ☐ Never safe

**B11.** History of work-related injury or occupational exposure:
☐ Yes ☐ No

*(If No, skip to Section C)*

**B12.** If yes, did it result in medically excused absenteeism?
☐ Yes ☐ No ☐ Not applicable

**SECTION C: PREVALENCE AND PATTERN EXCUSED WORK ABSENTEEISM**

**Recall period: past 12 months**

**C1.** Have you received a medical excuse certificate from the staff clinic during this period?
☐ Yes ☐ No
*(If No, skip to Section E)*

**C2.** How many times were you medically excused from work?
☐ Once ☐ 2–3 times ☐ ≥4 times

**C3.** Total number of workdays missed due to medical excuse:
☐ 1 day ☐ 2–3 days ☐ 4–7 days ☐ >7 days

**C4.** Duration of your most recent medical excuse:
☐ 1 day ☐ 2–3 days ☐ ≥4 days

**C5.** Was the absence recurrent for the same illness?
☐ Yes ☐ No

**SECTION D: MEDICAL CAUSES OF ABSENTEEISM**

**D1.** Medical condition(s) responsible for medically excused absence (tick all that apply):
☐ Infectious illness (Malaria, Typhoid, Respiratory infections)
☐ Musculoskeletal pain/disorder (Back pain, neck strain, waist pain etc)
☐ Gastrointestinal illness
☐ Cardiovascular condition (e.g. hypertension)
☐ Reproductive/gynecological condition
☐ Mental health or stress-related condition (Burnout)

☐ Injury/ Surgery
☐ Skin disease
☐ Others (specify): __________

**D2.** Do you have any diagnosed chronic medical condition?
☐ Yes ☐ No

*(If No, skip to Section E)*

**D3.** If yes, please indicate all that apply:
☐ Hypertension
☐ Diabetes mellitus
☐ Asthma / Chronic respiratory disease (e.g., COPD)
☐ Sickle cell disease
☐ Cardiovascular disease (other than hypertension, e.g., heart failure, arrhythmia)
☐ Peptic ulcer disease / Chronic gastrointestinal disorder
☐ Chronic kidney disease
☐ Mental health disorder (e.g., depression, anxiety, burnout)
☐ Musculoskeletal disorder (chronic back pain, arthritis, etc.)
☐ HIV/AIDS
☐ Thyroid disorder
☐ Other (specify): __________

**SECTION E: PSYCHOSOCIAL FACTORS**

*(Short stress assessment)* For each statement, tick the option that best describes you:

#### Job stress

For each statement, tick the option that best describes you.

| Item / statement | Strongly disagree (1) | Disagree (2) | Neutral (3) | Agree (4) | Strongly agree (5) |
| --- | --- | --- | --- | --- | --- |
| E1. I feel emotionally exhausted by my work. | ☐ | ☐ | ☐ | ☐ | ☐ |
| E2. My job demands are excessive. | ☐ | ☐ | ☐ | ☐ | ☐ |
| E3. I feel supported at work when I am ill. | ☐ | ☐ | ☐ | ☐ | ☐ |
| E4. Work stress negatively affects my health. | ☐ | ☐ | ☐ | ☐ | ☐ |
| E5. I often feel mentally drained after a shift. | ☐ | ☐ | ☐ | ☐ | ☐ |
| E6. I feel I have no control over my workload. | ☐ | ☐ | ☐ | ☐ | ☐ |

#### Workplace support

For each statement, tick the option that best describes you.

| Item / statement | Strongly disagree (1) | Disagree (2) | Neutral (3) | Agree (4) | Strongly agree (5) |
| --- | --- | --- | --- | --- | --- |
| E7. My supervisor supports staff members when they are ill. | ☐ | ☐ | ☐ | ☐ | ☐ |
| E8. My colleagues assist when workload becomes overwhelming. | ☐ | ☐ | ☐ | ☐ | ☐ |
| E9. I feel comfortable requesting sick leave. | ☐ | ☐ | ☐ | ☐ | ☐ |
| E10. My department has adequate staffing. | ☐ | ☐ | ☐ | ☐ | ☐ |
| E11. Management cares about staff well-being. | ☐ | ☐ | ☐ | ☐ | ☐ |
| E12. In my workplace, staff are not judged for taking sick leave when genuinely ill. | ☐ | ☐ | ☐ | ☐ | ☐ |

**SECTION F: INSTITUTIONAL AND POLICY-RELATED FACTORS**

**F1**. How easy is it to obtain a medical excuse certificate at UNTH?
☐ Easy ☐ Moderate ☐ Difficult ☐ Not sure

**F2.** Do you think some staff misuse medical excuse certificates?
☐ Yes ☐ No ☐ Not sure

**F3.** Do you believe current sick-leave policies adequately support staff health?
☐ Yes ☐ No ☐ Not sure

**F4.** During the past 12 months, how often have you worked while ill because you were unable to take sick leave?
☐ Frequently ☐ Occasionally ☐ Never

**F5.** Reasons for working while ill (tick all that apply):
☐ Fear of salary deduction
☐ Fear of disciplinary action
☐ Heavy workload/no replacement
☐ Pressure from supervisor
☐ Concern for patients

☐ Others (specify): ______
☐ Not applicable

**F6.** In your opinion, what can be done to reduce medically excused absenteeism?

Thank you for your participation.
